# Target Trial Emulation in biobank data: estimating the effect of cholesterol-lowering therapy and PRS on cardiovascular diseases in the Estonian Biobank

**DOI:** 10.64898/2026.12.04.26369574

**Authors:** Saskia Kuusk, Anastassia Kolde, Lili Milani, Krista Fischer

**Affiliations:** Institute of Mathematics and Statistics, University of Tartu, Tartu, Estonia; Estonian Genome Centre, Institute of Genomics, University of Tartu, Tartu, Estonia

**Keywords:** target trial emulation, causal inference, biobank, statins, polygenic risk score, cardiovascular disease

## Abstract

**Background:** Target trial emulation (TTE) is increasingly used to estimate causal effects from observational data, but valid inference relies on strong identifiability assumptions. Using data from the Estonian Biobank (EstBB), we estimated the effect of statin initiation on cardiovascular disease (CVD) and assessed whether coronary artery disease polygenic risk score (CAD PRS) modified treatment effects. We also evaluated the prognostic value of CAD PRS within a TTE framework.

**Methods:** Using EstBB data, we emulated a sequence of monthly trials between 2010 and 2019. Eligible participants were classified as statin initiators or non-initiators and followed until CVD, death, or censoring. Three cardiovascular outcomes were considered. Intention-to-treat effects of statin initiation and risks across CAD PRS categories were estimated using the parametric g-formula.

**Results:** The emulation included 225 512 eligible person-trials, of which more than 1,100 were statin initiators. The estimated 5-year risk ratios (95% confidence intervals [CI]) for statin initiation were 1.29 (1.07–1.55) for the composite cardiovascular outcome, 0.89 (0.70–1.14) for major cardiovascular events, and 1.00 (0.73–1.36) for cardiovascular mortality. Individuals in the top 10% of the CAD PRS distribution had a 5-year risk ratio of 1.62 (1.54–1.70) compared with individuals in the lower 90%. No evidence of treatment effect modification across CAD PRS categories was found.

**Conclusions:** Estimated treatment effects varied across outcome definitions and differed from those reported in randomised trials, highlighting the sensitivity of TTE analyses to violations of identifiability assumptions. In contrast, CAD PRS showed strong prognostic value for CVD risk, demonstrating how TTE can be used to estimate treatment effects and assess prognostic risk stratification in biobank data.

**Key messages:**

- We evaluated the effects of statin initiation and coronary artery disease polygenic risk score on cardiovascular disease risk using target trial emulation in biobank data.
- Statin effect estimates were highly sensitive to outcome definitions, eligibility criteria, and assumptions about early follow-up, whereas the polygenic risk score showed expected association with cardiovascular disease risk.
- These findings highlight the importance of carefully assessing identifiability assumptions in observational causal analyses and demonstrate that polygenic risk score effects can be meaningfully estimated within a target trial emulation framework.

## 1 Introduction

The impact of widely prescribed medications on lowering the long-term risk of chronic diseases is a frequent focus of public health research. The “gold standard” in these study designs is randomised controlled trials (RCTs) [1], which often face ethical and practical burdens. With the rise of large databases, including population-based cohorts with electronic health records, the ability to estimate causal effects in observational studies is gaining increased attention. One approach to estimating causal effects from observational data is target trial emulation (TTE), which aims to mimic the protocol of a hypothetical randomised experiment [2]. The growing availability of biobank data creates new opportunities for applying TTE in public health research. By combining longitudinal health records with genetic and other individual-level information, biobanks provide rich data for studying treatment effects and long-term health outcomes. However, violations of identifiability assumptions may not be apparent and can lead to biased estimates. Here, we use TTE in biobank data to illustrate challenges in obtaining valid causal estimates.

We emulate a target trial to estimate the observational analogues of the intention-to-treat effects of statins, a cholesterol-lowering therapy, on cardiovascular disease (CVD) among people with high cholesterol [2]. RCTs have established the protective effect of cholesterol-lowering therapies, whereas observational studies are susceptible to substantial confounding by indication [3, 4]. Statins therefore provide a useful example for illustrating the limitations of causal inference from observational data. We describe the protocol of the target trial and then emulate it using observational data from the Estonian biobank (EstBB). Since various polygenic risk scores are available in EstBB, we employed the target trial framework to estimate the impact of the coronary artery disease polygenic risk score (CAD PRS) and to investigate whether there is effect modification by CAD PRS on the treatment effect.

## 2 Methods

### 2.1 Study population

The EstBB is a population-based biobank that includes about 20% of Estonia’s adult population. Although not a random sample, EstBB participants are generally representative of the Estonian population in terms of gender, age, and geographical distribution [5, 6]. EstBB contains genetic, health, environmental, lifestyle, and dietary data. Approximately 65.4% of participants are women, and CVD (hypertension, ischaemic heart disease, other heart diseases, and/or cerebrovascular disease) has been diagnosed in approximately 113 000 participants (53%). Cholesterol-lowering therapies from the statin class have been prescribed to approximately 53 500 participants, of whom around 51 000 have purchased the medication.

Previous analyses indicate that participants from two EstBB recruitment waves have different baseline hazards and mortality rates. Participants enrolled by 2015 had higher mortality than those enrolled later. [5]

### 2.2 Cholesterol measurement and statin prescription

The low-density lipoprotein cholesterol (LDL-C) and total cholesterol (Total-C) measurements are retrieved from the electronic health records and outliers are removed. Missing values are obtained by interpolation (see details in Supplementary S1).

In Estonia, all statins are available exclusively by prescription. The drug prescription database covers all outpatient drug prescriptions. Prescriptions are recorded in the electronic health records according to the Anatomical Therapeutic Chemical (ATC) classification system [7].

## 3 The protocol of the target trial

We begin by outlining the protocol of the target trial that would have been conducted if all resources had been available. This hypothetical trial serves as the basis of the sequence of monthly trials emulated using observational data. The target trial protocol and its observational emulation are summarised in Table 1.

**Table 1.** Summary of the target trial protocol components and their emulation using observational data.

|  | **Target trial protocol** | **Emulation using observational data** |
|---|---|---|
| **Eligibility criteria** | Age 40-85 at baseline<sup>a</sup>;<br>No known history of CVD<sup>b</sup>;<br>No previous statin prescription;<br>LDL-C ≥ 4 or, if LDL-C is not measured, Total-C ≥ 6.5 at baseline;<br>No history of major chronic illness.<sup>c</sup> | Same, except participants have a complete his-tory of all potential confounders, and the base-line cholesterol value, if missing, is interpolated as described in Section 2.2. |
| **Treatment strategies** | 1. Receive a statin prescription at baseline;<br>2. Don't receive a prescription at baseline. | Same as in the target trial. |
| **Assignment procedures** | Participants are randomly assigned to treatment strategies. The patient and the treating physician are aware of their treatment strategies. | Treatment assignment is assumed to be random at baseline within levels of sex, education, age, smoking, LDL-C, SBP, diabetes, BMI, hyper-tension, dyslipidemia, history of angina pectoris, calendar year, number of general practitioner visits in the past 24 months, and use of other medications<sup>d</sup> in the last 24 months. |
| **Follow-up period** | The follow-up period begins at randomisation and ends at the occurrence of the first of the following events: death, 10 years without an event or death, end of the trial<sup>e</sup>, or the event of interest. | Same as in the target trial. |
| **Outcomes** | 1. Ischemic heart disease, cerebral infarction, except cerebral infarction due to non-pyogenic venous thrombosis of the brain or cardiovascular death;<br>2. Acute myocardial infarction, cerebral in-farction (except cerebral infarction due to non-pyogenic venous thrombosis of the brain) or car-diovascular death;<br>3. Cardiovascular death. | Same, except in the emulated trial, we are limited to identifying outcomes by the corresponding ICD-10 codes. In the first outcome of interest, the emulated outcome does not include angina pectoris. |
| **Causal contrast of interest** | Intention-to-treat effect. | Same as in the target trial. |
| **Analysis plan** | Intention-to-treat analysis. | Same as in the target trial, except that estimates are adjusted for baseline covariates and are esti-mated in two separate cohorts. |

Abbreviations: CVD = cardiovascular disease; LDL-C = LDL-cholesterol; Total-C = Total cholesterol; SBP = systolic blood pressure; BMI = body mass index; ICD-10 = International Statistical Classification of Diseases and Related Health Problems, Tenth Revision.
<sup>a</sup> Baseline is the start of the trial in January 2010.
<sup>b</sup> Defined as ischemic heart disease or cerebral infarction, except cerebral infarction due to non-pyogenic venous thrombosis of the brain.
<sup>c</sup> Defined as heart failure, cancer, schizophrenia, or dementia.
<sup>d</sup> Defined as antihypertensives, diuretics, beta-blockers, calcium antagonists, renin angiotensin aldosterone system inhibitors, and other lipid-lowering drugs.
<sup>e</sup>End of the trial is in February 2025.

### 3.1 Eligibility criteria

The target trial will include participants between 40 and 85 years of age at the start of the trial, whose cholesterol levels were found to be high enough to warrant cholesterol-lowering therapy. This means an LDL-C level of 4 mmol/L or higher or, when an LDL-C measurement is not available, a Total-C level of 6.5 mmol/L or higher. Individuals eligible for the study must not have previously received statin prescriptions or have a history of ischemic heart disease or cerebral infarction (except cerebral infarction due to non-pyogenic venous thrombosis of the brain), heart failure, cancer, schizophrenia, or dementia.

### 3.2 Treatment strategies

The target trial defines two mutually exclusive treatment strategies: (1) receive a statin prescription within the baseline month; (2) do not receive a prescription or receive it after the baseline month.

### 3.3 Assignment procedures

Participants who meet the eligibility criteria are randomly assigned to one of the two treatment strategies without blinding.

### 3.4 Follow-up period

Participants’ follow-up starts at randomisation and ends with the earliest occurrence of the outcome of interest, death, 10 years without an outcome or death, or the end of the trial in February 2025.

### 3.5 Outcomes

The three events of interest are specified as (1) ischemic heart disease, cerebral infarction, except cerebral infarction due to non-pyogenic venous thrombosis of the brain or cardiovascular death; (2) acute myocardial infarction, cerebral infarction (except cerebral infarction due to non-pyogenic venous thrombosis of the brain) or cardiovascular death; (3) cardiovascular death.

### 3.6 Causal contrasts of interest

The target trial aims to estimate an intention-to-treat (ITT) effect to compare the two treatment strategies. The ITT effect reflects the causal contrast between assigning all participants to one treatment versus the other, regardless of adherence or deviations from the assigned strategy. In the target trial, the ITT reflects the effect of randomisation. The effect measure of interest is defined as the ratio of the counterfactual risks had everyone in the study population followed treatment strategy *A* = 1 compared to the risks had everyone followed *A* = 0.

### 3.7 Analysis Plan

Although pooled logistic regression is commonly used in causal survival analysis, a Cox PH model was considered sufficient for the analysis in the hypothetical randomised trial, given that treatment assignment is defined at baseline, and the estimand of interest is the ITT effect [8]. The model would be of the form *h*(*t*|*A*) = *h*_0_(*t*) · exp(*βA*), where A is a binary indicator for treatment assignment and the time scale is “time since start of follow-up.” This model estimates the average hazard ratio (HR) comparing treated versus non-treated individuals. Rather than relying solely on the HR as a measure of the treatment effect, given its limitations in causal interpretation, we would use the fitted model to predict the individual-level survival probabilities *Ŝ*(*t*|*A* = *a*) = *Ŝ*_0_(*t*)^exp(*β̂a*)^ under two hypothetical treatment scenarios by setting *A* = 0 and *A* = 1 [9, 8]. These survival probabilities would be averaged across the study population to obtain the marginal survival curves that represent the counterfactual survival under each strategy.

### 3.8 Assessment of effect modification

*Post hoc* analyses of randomised trials indicate that statin therapy leads to larger absolute and relative risk reductions for coronary artery disease (CAD) among people with higher polygenic risk score (PRS). [10, 11]. The target trial would also assess whether the causal effect of statin initiation on CVD differs between the lower 90% and top 10% of the CAD PRS distribution, as well as the prognostic association between CAD PRS and CVD risk. (see details in Supplementary S2)

### 3.9 Competing events

Death to any other cause than CVD is a competing event in this trial, as individuals cannot experience the outcome of interest after they have died. In the hypothetical target trial, deaths from causes other than CVD would be treated as cencoring events. Therefore, our estimates represent the effect of treatment initiation on CVD in a hypothetical population in which deaths from causes other than CVD do not occur or are unrelated to CVD risk factors (after adjusting for measured covariates).

## 4 Emulation of the target trial using observational data from EstBB

We emulated the target trial using data from the EstBB. Specifically, we emulated a series of trials starting each consecutive month from January 2010 to December 2019. The creation of sequential trials is explained further in Section 4.8.

### 4.1 Eligibility criteria

The interpolated values for cholesterol measurements described in Supplement S1 are used for assessing eligibility of high cholesterol. All other criteria in the target trial were also assessed based on prescription records, diagnosis histories and participant-level data. The analysis was restricted to individuals with complete information on all confounders, which are listed in Section 4.3.

### 4.2 Treatment strategies

The treatment strategies in the emulated trials are the same as in the target trial. Still, participants may not purchase the prescription or fully adhere to the treatment plan.

### 4.3 Assignment procedures

In contrast to the hypothetical target trial, treatment was prescribed by the participant’s physician rather than being randomly assigned, and the patient is aware of the assigned treatment strategy. Conditional exchangeability of treatment initiation was assumed given the following baseline covariates: sex, education, age, smoking, imputed LDL-C, systolic blood pressure (SBP), diabetes, body mass index (BMI), hypertension, dyslipidemia, history of angina pectoris, calendar year, number of general practitioner visits in the past 24 months, and use of the following medications in the last 24 months: antihypertensives, diuretics, beta-blockers, calcium antagonists, renin angiotensin aldosterone system inhibitors and other lipid-lowering drugs (see details about confounders in Supplementary S3).

### 4.4 Follow-up and outcomes

Follow-up is the same as in the target trial, except in the emulated trial, we are limited to identifying outcomes using the International Statistical Classification of Diseases and Related Health Problems, Tenth Revision (ICD-10). The outcomes of interest are classified according to the ICD-10 system as:

1. Composite cardiovascular outcome (CompCVD): I21, I23-I25, I63 (except I63.6) or death with the primary cause from I00-I99;
2. Major cardiovascular event outcome (MajorCVD): I21, I63 (except I63.6) or death with the primary cause from I00-I99;
3. Cardiovascular mortality outcome (CVDdeath): death with the primary cause from I00-I99.

The ICD-10 codes listed correspond to the outcomes of interest in the target trial. However, CompCVD, which includes ischemic heart diseases, does not include angina pectoris (I20) in the emulated trial. This diagnosis was hypothesised to be poorly defined in available data based on clinical practices, and it is more commonly diagnosed in participants with more frequent healthcare visits. Therefore, including I20 diagnosis could introduce bias into the estimated treatment effect. Instead, as mentioned in Section 4.3, the diagnosis is included as a baseline confounder.

### 4.5 Causal contrast of interest

The causal contrast of interest is the same as in the target trial.

### 4.6 Analysis plan

The ITT analysis followed the approach specified for the target trial. Given that both the treatment status and confounders were measured at baseline, the Cox PH modelling approach was retained. The Cox PH model was extended to include the set of baseline covariates *L* specified in Section 4.3. We average the predicted survival probabilities under both scenarios over the study population to obtain the marginal survival probabilities *Ŝ*(*t*|*A* = 1) and *Ŝ*(*t*|*A* = 0), i.e., we standardise the survival probabilities to the confounder distribution.

Because EstBB consists of two cohorts with different baseline hazards, we estimate the mean survival probabilities for each cohort and calculate the effect estimates for each. Because data from 120 trials are pooled to obtain effect estimates, variance estimates for the effect measures are obtained via bootstrapping with 200 samples. Finally, the combined effect estimate is calculated using a fixed-effects meta-analysis of cohort-specific estimates. The standardised survival probabilities were converted into 5-year risks, from which risk ratios and risk differences (with CI-s) comparing statin initiation with non-initiation were calculated.

### 4.7 Sensitivity analysis

To assess whether the exclusion criteria are not too strict, we implemented a 2-year statin wash-out period (rather than requiring no prior statin use). We also conducted a sensitivity analysis excluding all participants with a history of angina pectoris to assess the robustness of the findings to changes in eligibility criteria. Additionally, we fitted delayed-entry models excluding the first year of follow-up, during which the effects of statins on CVD may not yet be apparent [12]. This sensitivity analysis assessed the robustness of the results to excluding the first year of follow-up.

### 4.8 Creating a sequence of trials

Since eligibility criteria can be met multiple times, we implement the sequential target trials methodology. This is also beneficial for increasing the number of initiators in our analysis. Sequential emulation was conducted by initiating a trial each month from January 2010 to December 2019. The same eligibility criteria are assessed at the start of every trial. Participants are classified as statin initiators and non-initiators, and data from all 120 trials are pooled together to obtain the estimates of the ITT effect of statin initiation.

## 5 Results

We emulated 120 trials from January 2010 to December 2019. This resulted in 224 512 person-trials corresponding to 9992 unique individuals. There are 4496 (45.0%) participants enrolled by 2015 (Cohort 1) and 5496 (55.0%) participants who enrolled later (Cohort 2). The number of treatment initiators for each outcome is 1144, 1170, and 1233, with approximately 68% of them from Cohort 1 across all outcomes. The median follow-up time is 7.1, 7.2, and 7.3 years for CompCVD, MajorCVD, and CVDdeath, respectively.

The baseline covariates differ between the treatment-initiator and non-initiator groups, as shown in Table 2 for CompCVD. The same applies to MajorCVD and CVDdeath. Of the 1114 initiators, 163 developed CompCVD; of 1170 initiators, 70 developed MajorCVD; and of 1233 initiators, 25 developed CVDdeath (Figure 1).

**Fig. 1.**
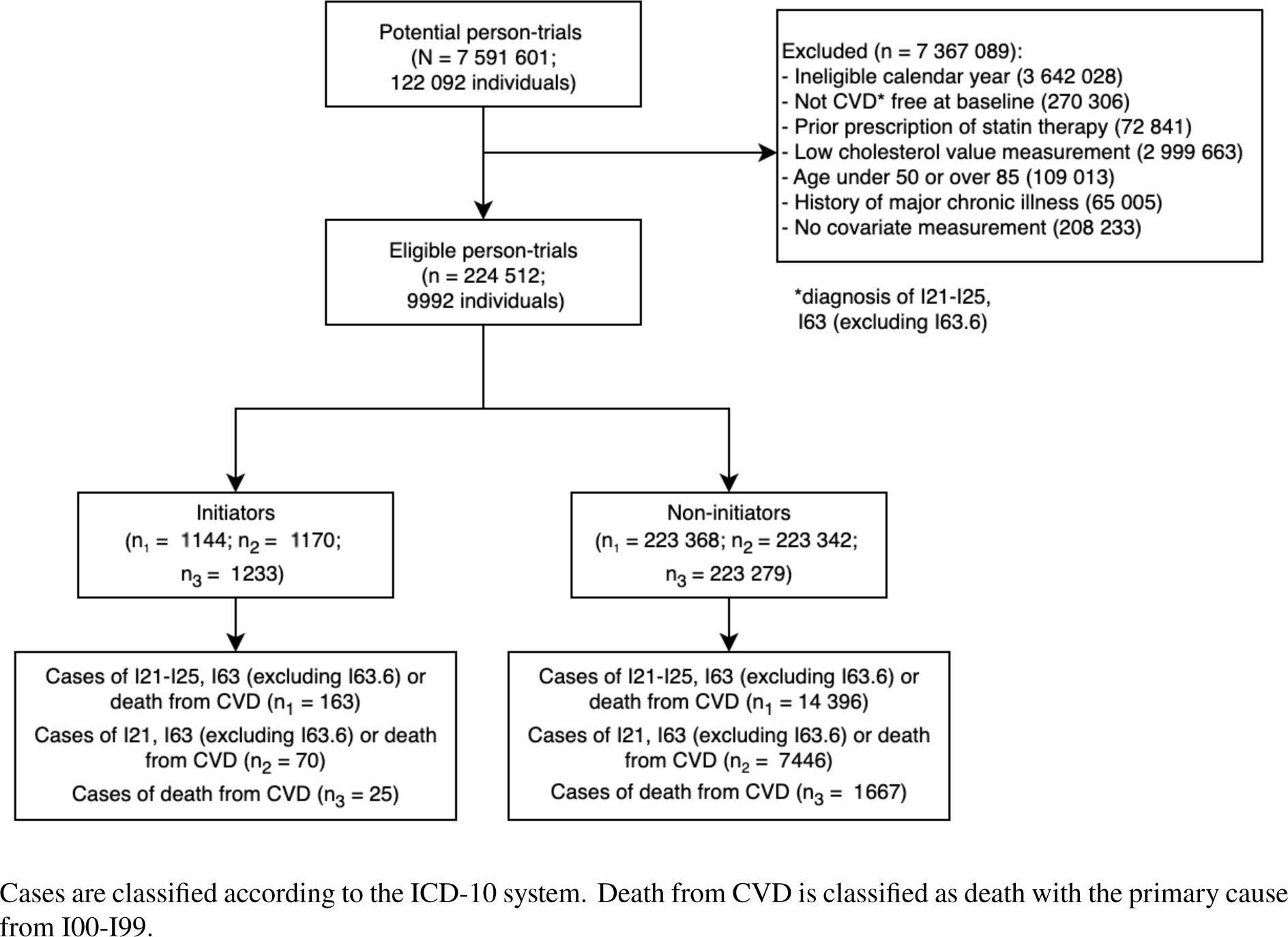
Flow diagram of sample selection and treatment assignment. Sub-indexed sample sizes correspond to separate outcomes of interest.

**Table 2.** Characteristics of initiators and non-initiators of statin therapy at the start of the trial’s follow-up, 2010–2019, for composite cardiovascular outcome.

|  | Non-initiators | Initiators | SMD |
|---|---|---|---|
| Person-trials (n) | 223 368 | 1144 |  |
| Age at trial start (mean (SD)) | 54.83 (8.61) | 57.45 (8.56) | 0.305 |
| Gender male (%) | 64 512 (28.9) | 358 (31.3) | 0.053 |
| Imputed LDL-C (mean (SD)) | 4.67 (0.56) | 4.95 (0.78) | 0.417 |
| Dyslipidemia (%) | 11 108 ( 5.0) | 75 ( 6.6) | 0.068 |
| Hypertension (%) | 88 199 (39.5) | 725 (63.4) | 0.492 |
| Diabetes (%) | 12 378 ( 5.5) | 164 (14.3) | 0.297 |
| Angina pectoris (%) | 19 783 ( 8.9) | 189 (16.5) | 0.232 |
| Calendar year (%) |  |  | 0.467 |
| 2010 | 1174 ( 0.5) | 36 ( 3.1) |  |
| 2011 | 2676 ( 1.2) | 55 ( 4.8) |  |
| 2012 | 5095 ( 2.3) | 61 ( 5.3) |  |
| 2013 | 8124 ( 3.6) | 80 ( 7.0) |  |
| 2014 | 12 836 ( 5.7) | 104 ( 9.1) |  |
| 2015 | 20 832 ( 9.3) | 121 (10.6) |  |
| 2016 | 30 722 (13.8) | 144 (12.6) |  |
| 2017 | 39 024 (17.5) | 142 (12.4) |  |
| 2018 | 46 440 (20.8) | 142 (12.4) |  |
| 2019 | 56 445 (25.3) | 259 (22.6) |  |
| SBP (mean (SD)) | 130.21 (16.10) | 135.11 (16.87) | 0.297 |
| BMI (mean (SD)) | 27.77 (4.74) | 28.78 (4.94) | 0.210 |
| No of GP visits (mean (SD)) | 5.18 (4.59) | 6.13 (4.96) | 0.200 |
| Second EstBB cohort<sup>a</sup> (%) | 104 056 (46.6) | 365 (31.9) | 0.304 |
| Medication use<sup>b</sup> (%) | 55 570 (24.9) | 492 (43.0) | 0.390 |
| Smoking status (%) |  |  | 0.140 |
| Current | 51 681 (23.1) | 334 (29.2) |  |
| Former | 52 804 (23.6) | 258 (22.6) |  |
| Never | 118 883 (53.2) | 552 (48.3) |  |
| Education (%) |  |  | 0.227 |
| Primary or basic | 8059 ( 3.6) | 57 ( 5.0) |  |
| Secondary | 113 893 (51.0) | 693 (60.6) |  |
| University | 101 416 (45.4) | 394 (34.4) |  |

Abbreviations: SMD = standardised mean difference; SD = standard deviation; LDL-C = LDL-cholesterol; SBP = systolic blood pressure; BMI = body mass index; GP = general practitioner; EstBB = Estonian Biobank.
<sup>a</sup> Defined as inclusion into the biobank after 2015.
<sup>b</sup> Defined as the use of antihypertensives, diuretics, beta-blockers, calcium antagonists, renin angiotensin aldosterone system inhibitors, and other lipid-lowering drugs.

Comparing statin initiation and non-initiation, the 5-year risk ratios (95% CI) combined by meta-analysis were found to be 1.29 (1.07 to 1.55) for CompCVD, 0.89 (0.70 to 1.14) for MajorCVD, and 1.00 (0.73 to 1.36) for CVDdeath (Figure 2; see also Supplementary S4, Table S1, Table S2 and Figure S1).

**Fig. 2.**
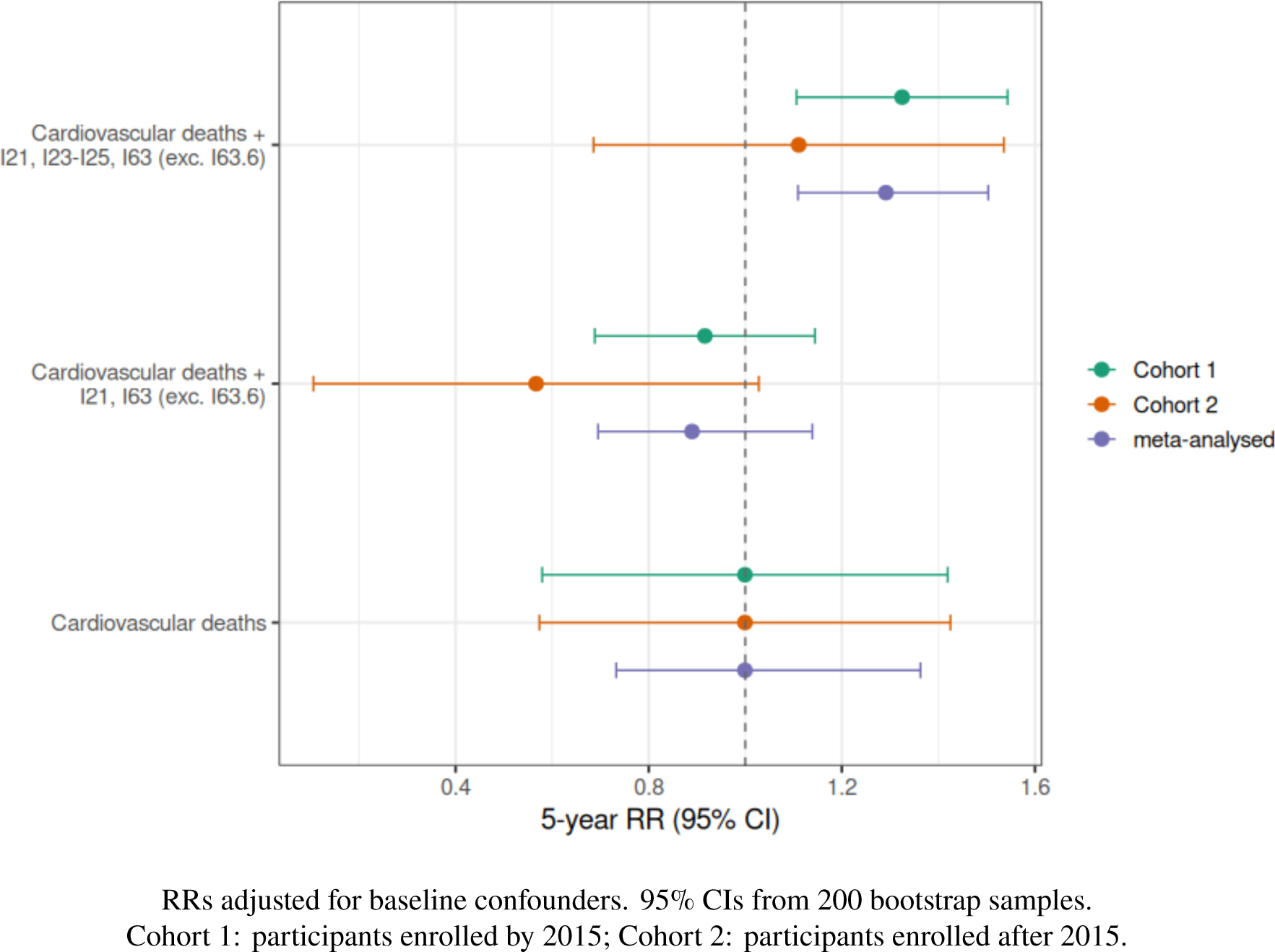
Risk ratio estimates with 95% confidence intervals for all outcomes of interest, shown separately for each cohort, and combined results by meta-analysis. A vertical dashed line at 1 indicates no association.

The impact of CAD PRS on MajorCVD was investigated, as MajorCVD was hypothesised to be the most accurately defined and contained sufficient cases. Individuals in the top 10% of the PRS distribution had a 5-year risk ratio (95% CI) of 1.62 (1.54 to 1.70) compared with the <90% PRS group. The 5-year relative and absolute effect estimates did not differ between the <90% and top 10% PRS categories. In the lower PRS group, the 5-year risk ratio (95% CI) was 0.84 (0.71 to 1.00) comparing statin initiators and non-initiators. The same effect was estimated to be 1.01 (0.66 to 1.56) in the higher PRS category (Table 3).

**Table 3.** 5-year risks, risk ratios, and risk differences (95% confidence intervals [CIs]) by coronary artery disease polygenic risk score categories for major cardiovascular event outcome. The cohort-specific estimates are combined by meta-analysis.

| PRS Category | Strategy | Risk % (95% CI) | RR (95% CI) | RD % (95% CI) |
|---|---|---|---|---|
| <90% | No statins | 2.12 (2.06; 2.19) | 1 (reference) | 0 (reference) |
|  | Statins | 1.6 (1.34; 1.92) | 0.84 (0.71; 1) | -0.25 (-0.5; -0.01) |
| top 10% | No statins | 3.27 (3.11; 3.44) | 1 (reference) | 0 (reference) |
|  | Statins | 3.13 (2.05; 4.76) | 1.01 (0.66; 1.56) | 0.04 (-1.08; 1.15) |

The additional restriction on eligibility criteria, which excluded individuals with a previous diagnosis of angina pectoris, resulted in 5-year risk ratios (95% CI) of 1.09 (0.84 to 1.34) in Cohort 1 and 1.04 (0.63 to 1.45) in Cohort 2, for CompCVD. Estimation for MajorCVD and CVDdeath in the restricted cohort was not possible due to a low number of cases. (Table 4; see also Supplementary Table S3)

**Table 4.** Cohort-specific 5-year risks ratios and risk differences (95% confidence intervals [CIs]) for the first outcome of interest after excluding participants with prior angina pectoris (ICD-10 code I20) diagnoses or implementing a delayed-entry model.

| Model | Cohort | RR (95% CI) | RD % (95% CI) |
|---|---|---|---|
| Excluding I20 | Cohort 1 | 1.09 (0.84; 1.34) | 0.45 (-0.8; 1.7) |
|  | Cohort 2 | 1.04 (0.63; 1.45) | 0.13 (-1.17; 1.42) |
| Delayed-entry | Cohort 1 | 0.91 (0.65; 1.17) | -0.32 (-1.29; 0.64) |
|  | Cohort 2 | 1.17 (0.58; 1.76) | 0.55 (-1.32; 2.41) |

Cohort 1: participants enrolled by 2015; Cohort 2: participants enrolled after 2015.

In Cohort 1, the 5-year risk ratio (95% CI) of CompCVD by the delayed-entry models was estimated at 0.91 (0.65 to 1.17). In contrast, the estimates in Cohort 2 were largely unchanged at 1.17 (0.58 to 1.76). (Table 4; see also Supplementary Table S3)

Relaxing the eligibility criteria to allow a 2-year statin wash-out period resulted in 5-year risk ratios (95% CI) 1.18 (1.00 to 1.36) in Cohort 1 and 1.06 (0.72 to 1.40) in Cohort 2 for CompCVD. For MajorCVD, the 5-year risk ratios (95% CI) were 0.86 (0.65 to 1.08) and 0.45 (0.14 to 0.76) for Cohort 1 and Cohort 2, respectively. The same effect estimates for CVDdeath were 1.08 (0.70 to 1.46) in Cohort 1 and 1.08 (0.69 to 1.47) in Cohort 2. (Figure 3; see also Supplementary Table S4)

**Fig. 3.**
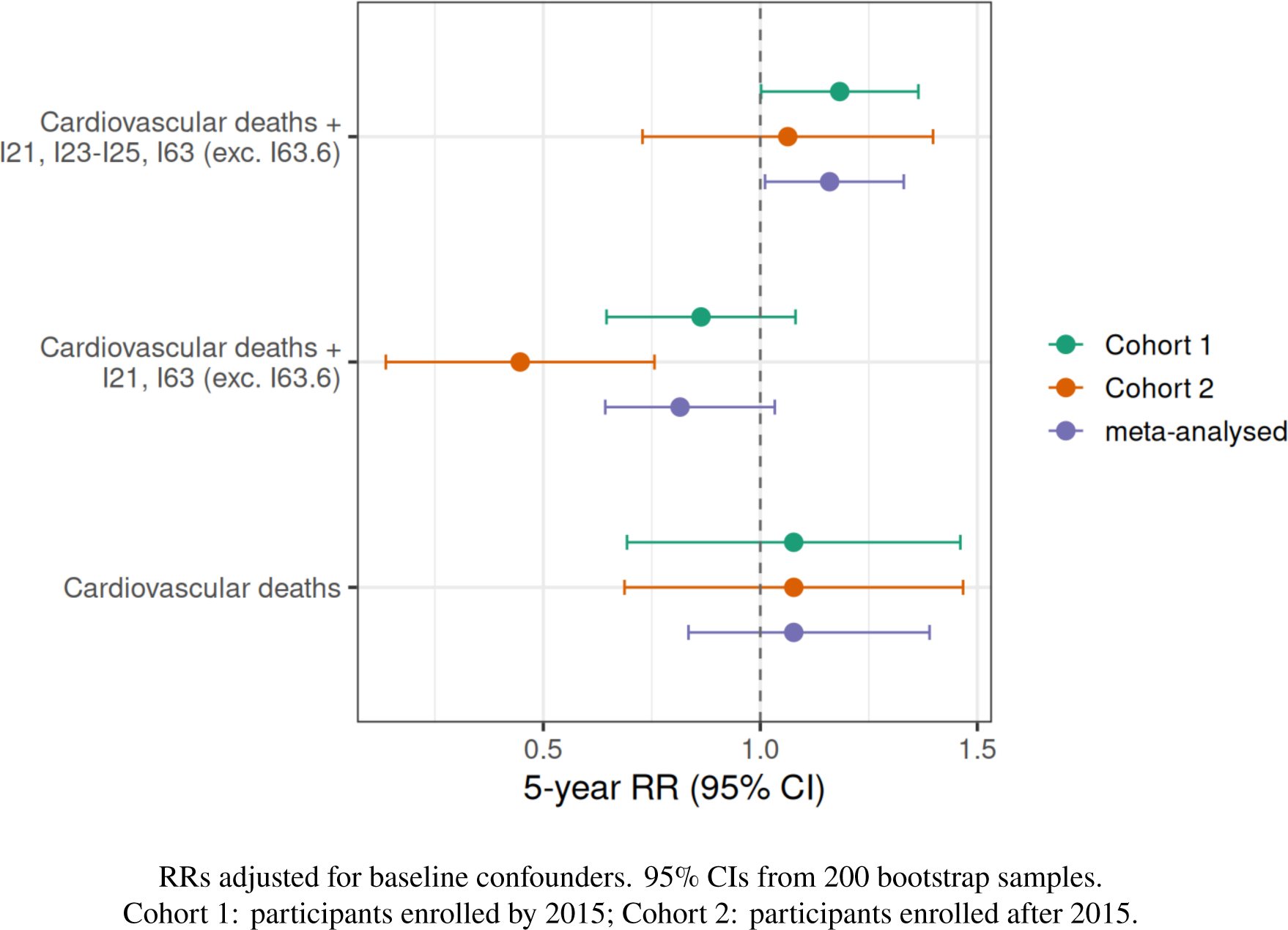
Risk ratio estimates when implementing a 2-year statin wash-out period, with 95% confidence intervals for all outcomes of interest, shown separately for each cohort, and combined results by meta-analysis. A vertical dashed line at 1 indicates no association.

## 6 Discussion

Our study emulated a target trial of statin initiation among older adults with elevated cholesterol, with incident cardiovascular disease as the primary outcomes. We used the data from electronic health records linked to the Estonian Biobank, together with genetic and metabolic data.

In our study, the broadest event definition yielded harmful treatment effects in one of the EstBB cohorts and the meta-analysis, which is inconsistent with established evidence from RCTs. These counterintuitive estimates were observed only for CompCVD, which has the higest event count but likely captures healthcare-dependent events, suggesting violation of identifiability assumptions and failure to estimate the causal effect of interest. Specifically, we hypothesise that a more precise and clinically specific outcome definition reduces misclassification of the outcome and satisfies the consistency condition. We anticipated this possible characteristic in our observational data and specified in the emulation protocol that angina pectoris could not be included in CompCVD due to potential misclassification, which didn’t improve consistency, as indicated by the results. Another potential explanation for bias in CompCVD is differential diagnostic timing. Individuals not receiving statins may be more likely to delay healthcare visits, whereas statin users are subject to more frequent clinical contact related to prescription follow-up, increasing the likelihood of earlier diagnosis and event recording.

For MajorCVD, treatment effects were in the expected protective direction. This further supports our hypothesis that CompCVD does not correspond to a well-defined counterfactual outcome, whereas MajorCVD is more clinically specific. The outcome CVDdeath had too few events for reliable estimation.

The causal estimates in our study rely on the assumption of no unmeasured confounding, violation of which cannot be fully ruled out. However, because the estimated effects differed in direction between CompCVD and MajorCVD, it is unlikely that baseline confounding alone explains the harmful effect observed for the first outcome.

The sensitivity analyses suggest that the primary results of CompCVD were influenced by early follow-up bias and cohort definition. Excluding individuals with prior angina pectoris attenuated effect estimates towards the null in both cohorts, indicating that part of the observed treatment effect may have been driven by differences in underlying CVD risk. However, adjusting for angina pectoris may not fully capture the underlying factors influencing treatment decisions, resulting in residual confounding related to disease severity and other clinical factors. Furthermore, potential misclassification of angina pectoris may have reduced the effectiveness of this adjustment.

The delayed-entry models reversed the harmful treatment effect in the higher-mortality Cohort 1, strongly suggesting that the original harmful effect was driven by early follow-up bias and, plausibly, reverse causation. In contrast, estimates in the healthier Cohort 2 remained largely unchanged, suggesting that early bias is less pronounced in the lower-risk group.

Relaxing the eligibility criteria from never-users to a 2-year statin wash-out period attenuated the harmful treatment effect observed for CompCVD. For MajorCVD in Cohort 2, treatment was associated with reduced risk. These findings suggest that restricting analyses to never-users may introduce selection bias, as treatment initiation may be driven by acute changes in health status. Alternatively, never-users may differ systematically in health status, behaviours, healthcare access, or prescribing practices. For CVDdeath, the higher risk ratio compared to the primary analysis suggests potentially different underlying mechanisms.

Another concern in observational studies is that there may not be people at both levels of treatment for every combination of the measured confounders. In our study, this positivity condition approximately holds as shown by the extent of overlap between the estimated overlap of the propensity scores in treatment initiator and non-initiator groups (Figure 4).

**Fig. 4.**
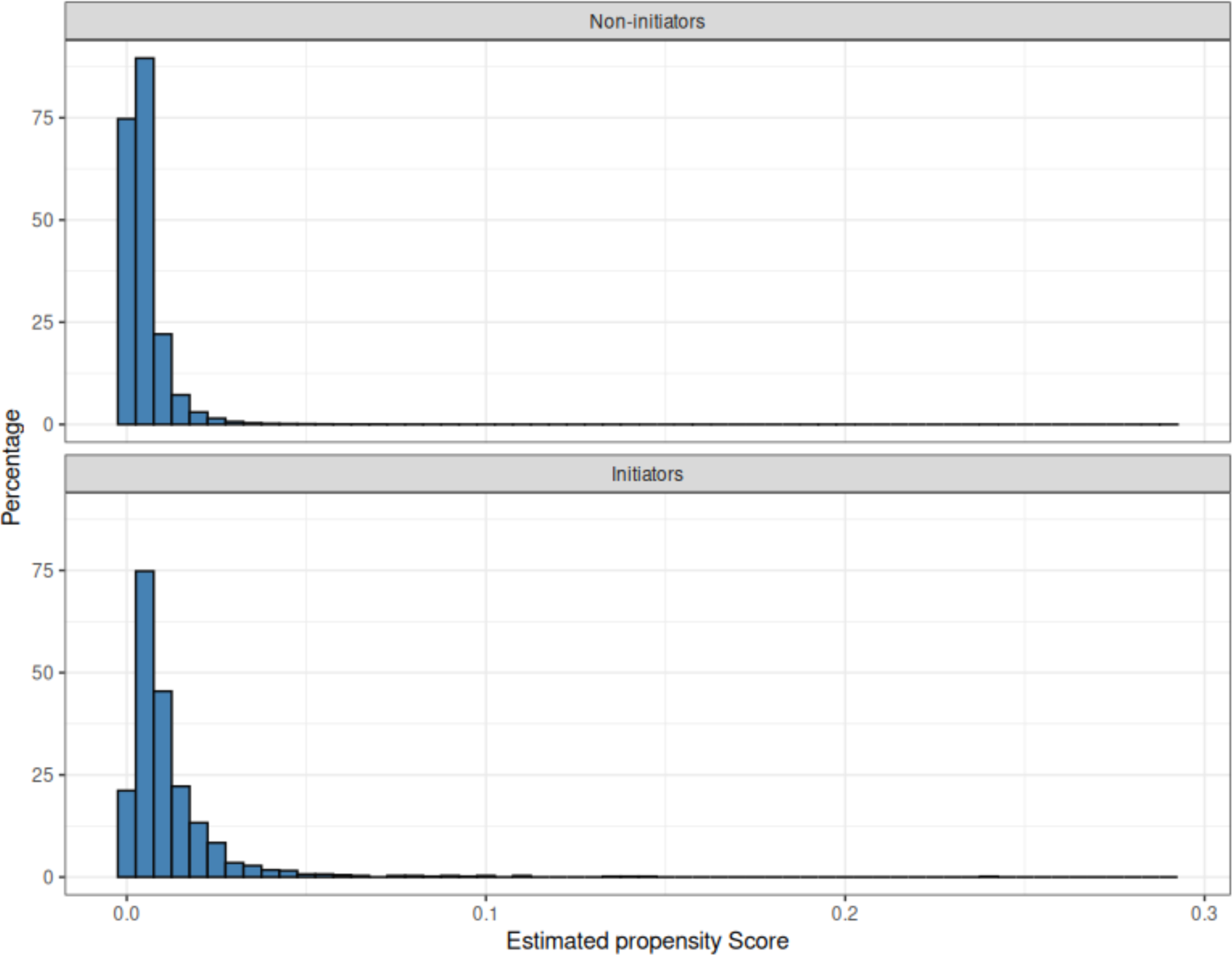
Distribution of estimated propensity for treatment initiation by treatment status at the start of the trials.

Additionally, as is inherent to biobanks, there is a selection bias in volunteer-based biobank analyses called “healthy volunteer bias,” which means the interpretation of results may not be applicable to the entire population.

We validated the prognostic effect of CAD PRS, with higher PRS corresponding to increased risk of MajorCVD. By evaluating the PRS effect in a hypothetical scenario without treatment initiation, we ensured that this effect results from baseline risk stratification rather than differences in treatment exposure, thereby successfully implementing the TTE framework for PRS effect estimation. However, no evidence of effect modification by CAD PRS on the treatment effect was observed.

Overall, the validity of causal estimates from biobank data depends on the identifiability assumptions and correct specification of the causal question. Violations of the emulation protocol may be difficult to detect, yet can substantially bias results. Our findings highlight the importance of carefully aligning study design, understanding data-generating processes, and biological mechanisms when conducting observational causal analyses.

## 7 Author contributions

All authors conceptualised the study. K.F. and S.K. designed the study methodology. S.K. ran the formal analysis and drafted the manuscript. K.F. led critical revisions of the manuscript. All authors reviewed, edited and approved the final version of the paper.

## 8 Supplementary data

Supplementary data are available at *IJE* online.

## 10 Ethics approval

The activities of the EstBB are regulated by the Human Genes Research Act, which was adopted in 2000 specifically for its operations. Individual-level data analysis in the EstBB was carried out under ethical approval 1.1-12/624 from the Estonian Committee on Bioethics and Human Research (Estonian Ministry of Social Affairs).

## Data Availability

Data access can be granted via the University of Tartu secure data analysis environment. The steps for issuing the data are available at https://genomics.ut.ee/en/content/estonian-biobank.

## 12 Acknowledgements

Data analysis was carried out in part in the High-Performance Computing Center of University of Tartu. We acknowledge the contributions of the Estonian Biobank research team, including Andres Metspalu, Lili Milani, Tõnu Esko, Reedik Mägi, Mait Metspalu, Mari Nelis, and Georgi Hudjashov, for their efforts in data collection, genotyping, quality control, and imputation.

## 14 Use of Artificial Intelligence (AI) tools

AI tools were used solely to improve readability and English grammar. There was no other use of AI tools.

