## Supplementary material for "Target Trial Emulation in biobank data: estimating the effect of cholesterol-lowering therapy and PRS on cardiovascular diseases in the Estonian Biobank"

### S1 Cholesterol measurement

The epicrises of EstBB participants are recorded in the Estonian National Health Information System, from which cholesterol measurements are also retrieved. Outliers in low-density lipoprotein cholesterol (LDL-C) and total cholesterol (Total-C) measurements were removed, adjusting for sex and age. Measurements where the difference between Total-C and LDL-C was greater than 4 mmol/L or where LDL-C was greater than Total-C on the same day were excluded to minimise the effect of data entry errors. If a cholesterol measurement value was missing for a particular month, we estimated the value(s) by interpolation with piecewise cubic polynomials. When interpolating backwards, information preceding the start of the first measurement month remains missing. The last observed value is carried forward for up to 24 months. For interpolation, only measurements before the first statin prescription are used.

### S2 Polygenic risk score

For clinical outcomes, the polygenic effect captures an individual's genetic propensity for disease. A polygenic risk score (PRS) for an individual summarises the cumulative effect of multiple genetic variants on a trait by weighting each variant according to its estimated effect size. Effect sizes are usually estimated from published genome-wide association studies. [13]

Several PRSs are available for the EstBB cohort, assessing the risk of individuals' phenotypes. One such score focuses on the risk of coronary artery disease (CAD), which is of interest in this study [14].

#### S2.1 Validation and effect modification of polygenic risk score

To validate the prognostic value of CAD PRS, we used a target trial emulation framework to estimate the average risk of developing CVD among individuals in <90% versus top 10% of CAD PRS distribution, under a hypothetical intervention in which no participant initiated statin therapy, conditional on baseline covariates. The Cox PH models included stratification by EstBB cohort, and the cohort-specific estimates were combined using meta-analysis. Variance estimates were obtained by bootstrapping with 200 resamples.

To determine whether CAD PRS has a modifying effect on the treatment effect, we estimate the standardised means in the <90% and top 10% PRS categories separately. The model also included stratification by EstBB cohort, and cohort-specific estimates were combined using meta-analysis. Variance estimates were obtained by bootstrapping with 200 resamples. To estimate whether the treatment effect differed between PRS categories, we compared the bootstrap distributions of the estimated log risk ratios between PRS groups.

### S3 Baseline confounders

Baseline education is defined as the highest known education status, and smoking, BMI, and SBP were the most recent values available. Smoking status and education were obtained through self-report questionnaires that participants completed during recruitment and later through electronic questionnaires. BMI values were trimmed to the range 20 – 40 $kg/m^2$ and SBP values to the range 100 – 180 mmHg.

Since the baseline LDL-C value was not available in 38% of person-trials (individuals who were eligible based on their Total-C measurement), the missing values were imputed by predictive mean matching, using other baseline covariates and LDL-C value obtained by nuclear magnetic resonance (NMR) from the participants’ plasma sample obtained upon inclusion to the EstBB. [5, 15]

### S4 Model fitting

We fitted three separate models for each outcome of interest. Since we hypothesised that different EstBB cohorts differ in baseline hazards and treatment effect estimates, we first stratified by cohort and also allowed the estimated treatment effects to vary across cohorts. We observed that the treatment effect estimates differed between the cohorts for the first and second events. The third event had too few cases to allow the treatment effect estimates to vary across cohorts. Based on this, we decided to fit models for the first and second events in two subgroups of the EstBB cohort (Cohort 1 and Cohort 2). The model for the third event, which could not be fitted in separate cohorts due to low number of cases, included only stratification by cohort. This approach allows for different baseline hazards, but the resulting effect estimate is the same for both cohorts.

### S5 Tables

**Supplementary Table S1.** Cohort-specific 5-year risk ratios (95% confidence intervals [CIs]) of all outcomes of interest on statins vs no statin initiation.

| Outcome | Cohort | RR (95% CI) |
| --- | --- | --- |
| Outcome 1 | Cohort 1 | 1.32 (1.1; 1.54) |
| | Cohort 2 | 1.11 (0.66; 1.57) |
| Outcome 2 | Cohort 1 | 0.92 (0.69; 1.14) |
| | Cohort 2 | 0.57 (0.11; 1.03) |
| Outcome 3 | Cohort 1 | 1 (0.58; 1.42) |
| | Cohort 2 | 1 (0.57; 1.42) |

Outcome 1: I21, I23-I25, I63 (except I63.6) or death with the primary cause from I00-I99; Outcome 2: I21, I63 (except I63.6) or death with the primary cause from I00-I99; Outcome 3: death with the primary cause from I00-I99; Cohort 1: participants enrolled in or before 2017; Cohort 2: participants enrolled after 2017.

**Supplementary Table S2.** Cohort-specific estimates, combined by meta-analysis, of 5-year risks, risk ratios, and risk differences (95% confidence intervals [CIs]) for all outcomes of interest.

| Outcome | Strategy | Risk % (95% CI) | RR (95% CI) | RD % (95% CI) |
| --- | --- | --- | --- | --- |
| Outcome 1 | No statins | 4.42 (4.32; 4.51) | 1 (reference) | 0 (reference) |
| | Statins | 6.27 (5.2; 7.54) | 1.29 (1.07; 1.55) | 1.22 (0.33; 2.1) |
| Outcome 2 | No statins | 4.43 (4.31; 4.55) | 1 (reference) | 0 (reference) |
| | Statins | 4.68 (3.67; 5.95) | 0.89 (0.7; 1.14) | -0.76 (-1.22; -0.29) |
| Outcome 3 | No statins | 0.04 (0.04; 0.05) | 1 (reference) | 0 (reference) |
| | Statins | 0.01 (0.01; 0.02) | 1 (0.73; 1.36) | 0 (-0.05; 0.05) |

Outcome 1: I21, I23-I25, I63 (except I63.6) or death with the primary cause from I00-I99; Outcome 2: I21, I63 (except I63.6) or death with the primary cause from I00-I99; Outcome 3: death with the primary cause from I00-I99.

**Supplementary Table S3.** Cohort-specific 5-year risks and risk ratios (95% confidence intervals [CIs]), combined by meta-analysis, for the first outcome of interest after excluding participants with prior angina pectoris (ICD-10 code I20) diagnoses or implementing a delayed entry model.

| Model | Strategy | Risk % (95% CI) | RR (95% CI) | RD % (95% CI) |
| --- | --- | --- | --- | --- |
| Excluding I20 | No statins | 4.09 (4.01; 4.18) | 1 (reference) | 0 (reference) |
| | Statins | 4.81 (3.94; 5.85) | 1.08 (0.88; 1.31) | 0 (-0.9; 0.9) |
| Delayed entry | No statins | 3.49 (3.42; 3.57) | 1 (reference) | 0 (reference) |
| | Statins | 3.47 (2.7; 4.45) | 0.97 (0.75; 1.24) | -0.14 (-1; 0.72) |

**Supplementary Table S4.** Cohort-specific 5-year risks, risk ratios, and risk differences (95% confidence intervals [CIs]) combined by meta-analysis, when implementing a 2-year statin wash-out period.

| Outcome | Strategy | Risk % (95% CI) | RR (95% CI) | RD % (95% CI) |
| --- | --- | --- | --- | --- |
| Outcome 1 | No statins | 4.98 (4.89; 5.07) | 1 (reference) | 0 (reference) |
| Outcome 1 | Statins | 6.16 (5.37; 7.06) | 1.16 (1.01; 1.33) | 0.7 (-0.09; 1.49) |
| Outcome 2 | No statins | 2.41 (2.35; 2.47) | 1 (reference) | 0 (reference) |
| Outcome 2 | Statins | 2.27 (1.79; 2.87) | 0.82 (0.64; 1.03) | -0.69 (-1.07; -0.31) |
| Outcome 3 | No statins | 0.08 (0.07; 0.08) | 1 (reference) | 0 (reference) |
| Outcome 3 | Statins | 0.05 (0.03; 0.06) | 1.08 (0.83; 1.39) | 0 (-0.05; 0.05) |

Outcome 1: I21, I23-I25, I63 (except I63.6) or death with the primary cause from I00-I99; Outcome 2: I21, I63 (except I63.6) or death with the primary cause from I00-I99; Outcome 3: death with the primary cause from I00-I99.

### S6 Figures

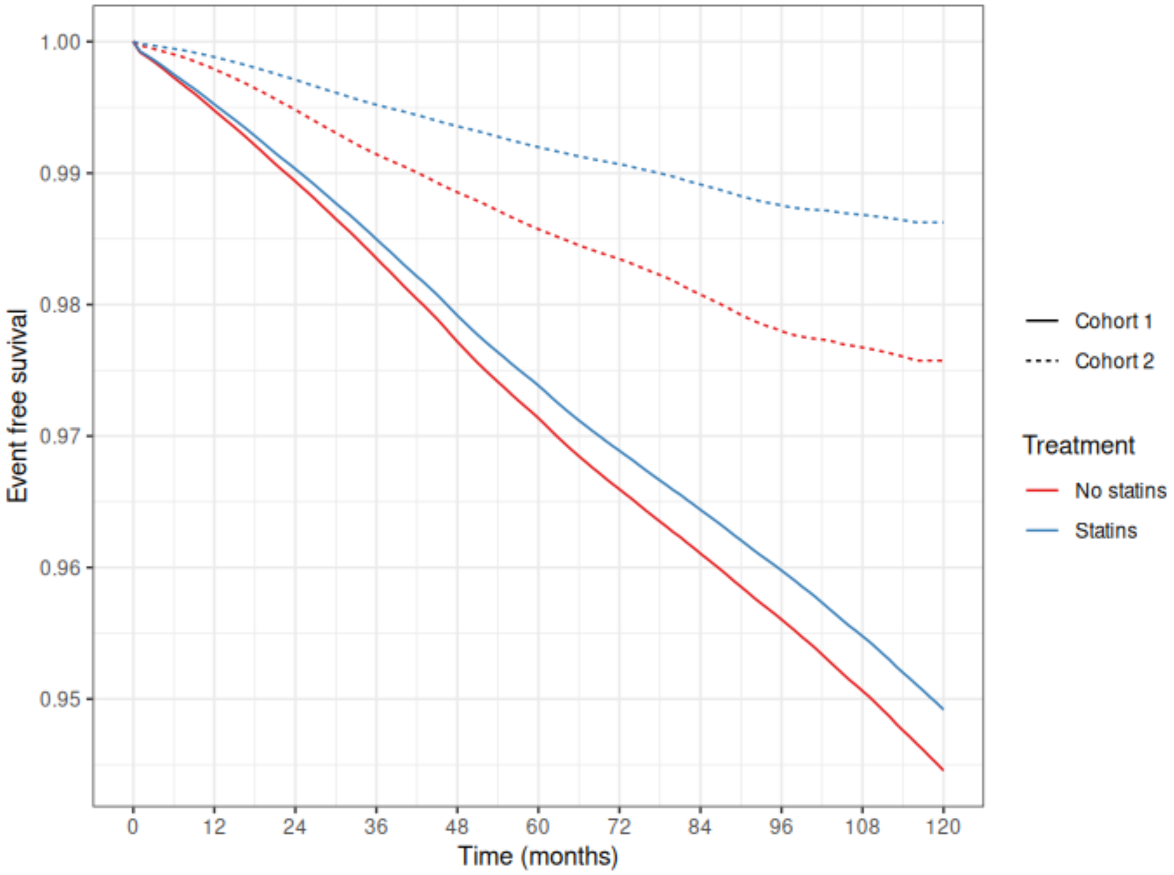


Cohort 1: participants enrolled in or before 2017; Cohort 2: participants enrolled after 2017.

**Supplementary Figure S1.** Intention-to-treat event-free survival curves for the second outcome of interest. The survival curves were standardised to the distribution of baseline confounders.
